# Machine learning-based prediction of bacterial Infection related hospital length of stay and inpatient mortality using routinely collected data from select tertiary hospitals in Uganda

**DOI:** 10.64898/2026.12.14.26370488

**Authors:** Racheal Claire Kyomukama, Andrew Walakira, Conrad Tumwine, Timothy M Rawson, Flavia Dhikusooka, Vivian Twemanye, Luca Miglietta, Khalifan Muwonge, Henry Mutegeki, Haliimah Nabakooza, Patricia Nabisubi, Elly Nuwamanya, Suzan Nakasendwa, Ellon Twinomuhwezi, Hope Mackline, Daudi Jjingo, Dathan M. Byonanebye, Francis Kakooza, Jonathan Mayito, Alison H Holmes, Andrew Kambugu, Ronald Galiwango

## Abstract

**Background:** Bacterial infectious syndromes impose substantial clinical and operational burdens on health systems in low- and middle-income countries (LMICs), where hospital capacity and diagnostic infrastructure are limited. Predicting hospital length of stay (HLOS) and inpatient mortality could improve clinical decision-making, resource allocation, and antimicrobial stewardship.

**Methods:** We analysed clinical and microbiological records from 2,511 patients admitted to nine tertiary hospitals in Uganda between April 2020 and November 2025, enrolled in two studies: Data-Driven Infrastructure for Combating Antimicrobial Resistance in Uganda (DARING; n = 1,913) and Centres for Antimicrobial Optimisation Network (CAMO-Net; n = 598). Eight regression models predicted HLOS, while seven classification models predicted mortality. Evaluation included cross-study validation (training on DARING, testing on CAMO-Net) and internal validation using combined data split into training (70%), validation (15%), and test (15%) sets. SHapley Additive exPlanations (SHAP) identified influential predictors.

**Results:** Median HLOS was 14.5 days (IQR 7–29), and inpatient mortality was 11.0% (277/2,511). LightGBM, Random Forest, XGBoost, and stacked regression consistently performed best for HLOS. LightGBM achieved the highest cross-study performance (R² = 0.72, MAE = 5.06 days, RMSE = 8.44 days), while Random Forest performed best internally (R² = 0.90, MAE = 2.93 days, RMSE = 5.67 days). Key predictors included admission ward, age, hospital, culture growth, and antimicrobial resistance. Mortality prediction was modest across studies, with logistic regression achieving the highest discrimination (ROC-AUC = 0.70, PR-AUC = 0.24). Internally, Balanced Random Forest performed best (balanced accuracy = 0.89, sensitivity = 0.86, specificity = 0.92, ROC-AUC = 0.96, PR-AUC = 0.89).

**Conclusions:** Machine learning accurately predicted HLOS across studies, supporting hospital resource planning in LMICs. Mortality prediction showed limited cross-study generalisability, highlighting the need for richer admission data and external validation before clinical implementation.

**Author Summary:** Bacterial infections remain a major challenge for hospitals in low- and middle-income countries, where limited resources make it difficult to manage patient care and plan hospital services effectively. Knowing how long patients are likely to stay in hospital and their risk of dying could help healthcare workers make informed decisions and improve the use of available resources.

In this study, we used routinely collected patient information from 2,511 patients admitted to nine hospitals in Uganda to develop models using artificial intelligence to predict hospital length of stay and the risk of death during hospitalisation. We assessed how well these models performed when applied to patient information from different studies.

We found that the models could predict hospital length of stay with good accuracy, even when tested on data from a different study. However, predictions of inpatient mortality were less reliable when models were tested on data from another study. Factors such as the hospital, admission ward, patient age, and antibiotic resistance influenced predictions.

Our findings suggest that these models could support hospital bed management and resource planning. However, further testing and improvement are needed before they can reliably support clinical decisions, particularly for predicting mortality.

## Background

Bacterial infections are the major cause of morbidity and mortality in low- and middle-income countries (LMICs). Bacterial pathogens were associated with an estimated 7.7million deaths in 2019, accounting for 56.2% of all infection related deaths and 13.6% of all deaths (1). Additionally, nosocomial infections many of which are mainly caused by bacterial pathogens affect approximately 13% of the patients contributing to prolonged hospitalization, increased health care and mortality (2). Furthermore, the nosocomial infections have been associated with antimicrobial resistance (AMR). When these infections are resistant to antimicrobial treatment, patients may face even longer hospital stays and a higher risk of inpatient mortality (3,4). Studies from other settings have also linked bacterial infections to longer admissions, mortality, morbidity, and increased health care costs especially in LMICs (5–8). These outcomes place additional demands on patients and health systems, particularly where hospital capacity, laboratory infrastructure, and access to newer antibiotics are limited.

Hospital length of stay (HLOS), the number of days an inpatient admission, is commonly used to assess hospital resource use and performance (9,10). Although longer stays may be clinically necessary for patients with complex illness, they occupy beds and require continued staff time and other resources, increasing costs and limiting capacity to admit other patients. Longer stays also increase a patient’s risk of hospital-acquired infections (11). Estimating HLOS could help hospitals anticipate these demands and plan bed capacity, staffing, and discharge needs.

Inpatient mortality is another important outcome for patients with bacterial infections, particularly when illness is severe or effective treatment is delayed. Identifying patients at increased risk of death could help clinicians prioritize closer monitoring, triage and timely escalation of care, including referral for intensive care when appropriate. Reliable mortality prediction could therefore support clinical decision-making and the allocation of limited hospital resources.

Machine learning approaches have increasingly been explored for predicting clinical outcomes using routinely collected data. Health systems such as Glasgow, APACHE and SOFA have been incorporated into health care in order to improve patient outcomes (12–14). Despite this potential for clinical utility, models for predicting HLOS and inpatient mortality among patients with bacterial infections remain limited in LMICs. Many existing models were developed in high-income countries (15). Thus, their performance may not transfer to settings with different pathogen profiles, treatment options, patient characteristics, and health system capacity (16). Models developed and evaluated using routine data from tertiary hospitals are therefore needed to assess whether routinely generated patient care data can support useful prediction in these contexts.

In this study, we developed and evaluated machine learning models for predicting HLOS and inpatient mortality at admission using routinely collected clinical and microbiological data from tertiary hospitals in Uganda. We compared model performance under cross-study and internal validation and used feature-importance analysis to identify the predictors that most influenced the predictions and the direction of their effects.

## Results

### Study population

Of the 2,511 patients included in the mortality analysis, 1,277 (50.9%) were female, 671 (26.7%) had at least one comorbidity, 270 (10.8%) had received antibiotics before admission and 1,151 (45.8%) had at least one resistant isolate (Table 1). The median age was 28 years (IQR = 13–46). Most patients were admitted to medical (742, 29.5%) or surgical (738, 29.4%) wards. Overall, 277 patients (11.0%) died in hospital. Death was more common among patients with a comorbidity (18.2% vs 8.4%) and among those admitted to high-dependency or intensive care units (30.7%) and varied between hospitals from 5.4% to 18.6%.

**Table 1:** Patient characteristics. (A) Hospital length of stay by patient characteristic among patients included in the HLOS analysis. (B) Patient characteristics by inpatient mortality among all patients.

| **A. Hospital length of stay (n = 2,358)** |  |  |  |  |
| **Characteristic** | **n** | **Median LOS, days (IQR)** | **p-value** |  |
|---|---|---|---|---|
| Overall | 2,358 | 14.5 (7.0–29.0) |  |  |
| Sex |  |  | 0.040 |  |
| Female | 1,209 | 14.0 (7.0–28.0) |  |  |
| Male | 1,149 | 15.0 (8.0–30.0) |  |  |
| Age, years (per unit increase)* | 2,358 | – | 0.069 |  |
| Referred from another facility |  |  | 0.291 |  |
| No | 1,867 | 14.0 (7.0–29.0) |  |  |
| Yes | 491 | 15.0 (8.5–29.0) |  |  |
| Number of infection sites (per unit increase) * | 2,358 | – | 0.428 |  |
| Any comorbidity |  |  | 0.347 |  |
| No | 1,722 | 14.0 (7.0–29.0) |  |  |
| Yes | 636 | 15.0 (7.0–31.0) |  |  |
| Antibiotics prescribed on admission |  |  | 0.377 |  |
| No | 494 | 16.0 (7.0–30.0) |  |  |
| Yes | 1,864 | 14.0 (7.0–29.0) |  |  |
| Culture growth |  |  | <0.001 |  |
| No | 1,167 | 12.0 (6.0–22.0) |  |  |
| Yes | 1,191 | 19.0 (9.0–37.0) |  |  |
| Antimicrobial resistance |  |  | <0.001 |  |
| No | 1,276 | 12.0 (6.0–22.0) |  |  |
| Yes | 1,082 | 19.0 (9.0–38.8) |  |  |
| Hospital |  |  | <0.001 |  |
| Hospital A | 315 | 16.0 (7.5–29.0) |  |  |
| Hospital B | 226 | 18.0 (10.0–35.8) |  |  |
| Hospital C | 202 | 8.0 (4.0–19.0) |  |  |
| Hospital D | 299 | 10.0 (5.0–20.5) |  |  |
| Hospital E | 524 | 17.0 (9.0–29.3) |  |  |
| Hospital F | 196 | 14.0 (7.0–29.3) |  |  |
| Hospital G | 177 | 22.0 (12.0–36.0) |  |  |
| Hospital H | 351 | 15.0 (7.0–31.5) |  |  |
| Hospital I | 68 | 12.0 (6.8–20.8) |  |  |
| Admission ward |  |  | <0.001 |  |
| Gynaecology | 205 | 15.0 (6.0–27.0) |  |  |
| ICU/HDU | 99 | 19.0 (10.0–35.0) |  |  |
| Maternity | 110 | 16.0 (7.3–29.0) |  |  |
| Medical | 681 | 11.0 (5.0–20.0) |  |  |
| NICU | 76 | 10.0 (6.0–16.0) |  |  |
| Orthopaedic | 84 | 26.0 (11.0–54.5) |  |  |
| Paediatrics | 403 | 11.0 (6.0–21.0) |  |  |
| Surgical | 700 | 21.0 (11.0–40.3) |  |  |
| **B. Patient characteristics by inpatient mortality (N = 2,511)** |  |  |  |  |
| **Characteristic** | **Overall (N = 2,511)** | **Survived (n = 2,234)** | **Died (n = 277)** | **p-value** |
| Age, years, median (IQR) | 28.0 (13.0–46.0) | 27.0 (12.0–46.0) | 35.0 (15.0–53.0) | 0.005 |
| Sex |  |  |  | 0.4 |
| Female | 1,277 (50.9) | 1,143 (51.2) | 134 (48.4) |  |
| Male | 1,234 (49.1) | 1,091 (48.8) | 143 (51.6) |  |
| Any comorbidity |  |  |  | <0.001 |
| No | 1,840 (73.3) | 1,685 (75.4) | 155 (56.0) |  |
| Yes | 671 (26.7) | 549 (24.6) | 122 (44.0) |  |
| Prior antibiotic use |  |  |  | 0.7 |
| No | 2,241 (89.2) | 1,992 (89.2) | 249 (89.9) |  |
| Yes | 270 (10.8) | 242 (10.8) | 28 (10.1) |  |
| Antimicrobial resistance |  |  |  | 0.0014 |
| No | 1,360 (54.2) | 1,185 (53.0) | 175 (63.2) |  |
| Yes | 1,151 (45.8) | 1,049 (47.0) | 102 (36.8) |  |
| Hospital |  |  |  | <0.001 |
| Hospital A | 333 (13.3) | 315 (14.1) | 18 (6.5) |  |
| Hospital B | 234 (9.3) | 213 (9.5) | 21 (7.6) |  |
| Hospital C | 220 (8.8) | 185 (8.3) | 35 (12.6) |  |
| Hospital D | 331 (13.2) | 307 (13.7) | 24 (8.7) |  |
| Hospital E | 555 (22.1) | 452 (20.2) | 103 (37.2) |  |
| Hospital F | 202 (8.0) | 179 (8.0) | 23 (8.3) |  |
| Hospital G | 192 (7.6) | 171 (7.7) | 21 (7.6) |  |
| Hospital H | 373 (14.9) | 348 (15.6) | 25 (9.0) |  |
| Hospital I | 71 (2.8) | 64 (2.9) | 7 (2.5) |  |
| Admission ward |  |  |  | <0.001 |
| Gynaecology | 213 (8.5) | 207 (9.3) | 6 (2.2) |  |
| ICU/HDU | 101 (4.0) | 70 (3.1) | 31 (11.2) |  |
| Maternity | 113 (4.5) | 109 (4.9) | 4 (1.4) |  |
| Medical | 742 (29.5) | 613 (27.4) | 129 (46.6) |  |
| NICU | 79 (3.1) | 62 (2.8) | 17 (6.1) |  |
| Orthopaedic | 99 (3.9) | 98 (4.4) | 1 (0.4) |  |
| Paediatric | 426 (17.0) | 388 (17.4) | 38 (13.7) |  |
| Surgical | 738 (29.4) | 687 (30.8) | 51 (18.4) |  |

LOS, length of stay; IQR, interquartile range; HDU, high-dependency unit; ICU, intensive care unit; NICU, neonatal intensive care unit. p-values are from Wilcoxon rank-sum tests for two-group comparisons and Kruskal–Wallis tests for more than two groups. \*Analyzed as a continuous variable; the p-value is from linear regression. Median (IQR) age was 27 (12–45) years, and median (IQR) number of infection sites was 1 (1–2).
Values are n (%) unless otherwise stated. HDU, high-dependency unit; ICU, intensive care unit; NICU, neonatal intensive care unit; IQR, interquartile range. p-values are from Wilcoxon rank-sum tests for continuous variables and Pearson’s chi-squared tests for categorical variables.

Among the 2,358 patients included in the HLOS analysis, the median length of stay was 14.5 days (IQR = 7–29). In unadjusted comparisons, median stay was longer for patients with culture growth (19 vs 12 days) and with antimicrobial resistance (19 vs 12 days) and varied between hospitals from 8 to 22 days (all p < 0.001). HLOS did not differ significantly by referral status, comorbidity or antibiotics prescription on admission (Table 1).

### Hospital length of stay

When the CAMO-Net dataset was used as the test set, performance varied widely across the eight models (Table 2). LightGBM performed best, with the lowest RMSE (8.44 days) and MAE (5.06 days) and the highest R² (0.72). The Stacked Regressor performed almost as well (RMSE = 8.57 days, MAE = 5.24 days, R² = 0.71), followed by XGBoost (R² = 0.64) and Random Forest (R² = 0.62), whose average errors were about one day higher than those of LightGBM (MAE 6.03 and 6.27 days, respectively). The remaining models performed considerably worse.

**Table 2:** Performance of machine learning models for predicting hospital length of stay on the CAMO-Net test set. Models are sorted from highest to lowest R²; ties are ordered by lower RMSE, then lower MAE.

| **Model** | **RMSE** | **MAE** | **R<sup>2</sup>** |
|---|---|---|---|
| LightGBM | 8.44 | 5.06 | 0.72 |
| Stacked Regressor | 8.57 | 5.24 | 0.71 |
| XGBoost | 9.43 | 6.03 | 0.64 |
| Random Forest | 9.70 | 6.27 | 0.62 |
| CatBoost | 11.98 | 7.90 | 0.43 |
| GBoost | 13.43 | 9.82 | 0.28 |
| SVR | 14.37 | 9.47 | 0.17 |
| Elastic Net | 15.97 | 12.18 | −0.02 |

CatBoost explained less than half of the variance in length of stay (R² = 0.43), while GBoost (R² = 0.28) and SVR (R² = 0.17) explained little. Elastic Net performed worst, with the highest RMSE (15.97 days) and MAE (12.18 days) and a negative R² (−0.02), meaning its predictions were no better than assigning the mean length of stay to every patient. For all models, RMSE was substantially larger than MAE, indicating that a few patients with long stays accounted for the largest prediction errors.

When records from both studies were combined, the four best-performing models improved substantially, while the overall ranking of models remained largely unchanged from the CAMO-Net test set (Table 3). Random Forest, fourth on the CAMO-Net test set, became the best-performing model, with the highest R² (0.90), the lowest RMSE (5.67 days) and an MAE of 2.93 days. The Stacked Regressor had the lowest MAE (2.77 days), with RMSE (6.20 days) and R² (0.89) identical to those of LightGBM, which had been the best model on the CAMO-Net test set (MAE = 2.90 days). XGBoost improved less than the other leading models and moved from third to fourth (R² = 0.83, MAE = 4.05 days). In contrast, the four weaker models did not benefit from combining the data. CatBoost (R² 0.43 to 0.26), GBoost (0.28 to 0.17) and SVR (0.17 to 0.14) all declined, and Elastic Net again performed no better than the mean (R² = −0.06). As a result, the gap between the strongest and weakest models widened. The MAE of the four leading models roughly halved, from 5.06–6.27 days to 2.77–4.05 days, whereas the weakest models still had average errors of 9–12 days. Unlike inpatient mortality, where model rankings reversed between settings, the same four models (LightGBM, Random Forest, XGBoost and the Stacked Regressor) performed best for length of stay in both settings, with LightGBM and the Stacked Regressor transferring best to the CAMO-Net cohort.

**Table 3:** Performance of machine learning models for predicting hospital length of stay on the combined DARING and CAMO-Net data. Models are sorted from highest to lowest R²; ties are ordered by lower RMSE, then lower MAE.

| **Model** | **RMSE** | **MAE** | **R<sup>2</sup>** |
|---|---|---|---|
| Random Forest | 5.67 | 2.93 | 0.90 |
| Stacked Regressor | 6.20 | 2.77 | 0.89 |
| LightGBM | 6.20 | 2.90 | 0.89 |
| XGBoost | 7.63 | 4.05 | 0.83 |
| CatBoost | 13.54 | 9.07 | 0.26 |
| GBoost | 14.34 | 10.33 | 0.17 |
| SVR | 14.62 | 9.87 | 0.14 |
| Elastic Net | 16.19 | 11.99 | −0.06 |

SHAP analysis of the Random Forest regressor, the best-performing model for hospital length of stay, showed that contextual factors and age contributed most to predictions (Figure 1). Admission ward was the most influential predictor (mean |SHAP value| = 0.218), followed by age at admission (0.178) and hospital (0.172). Microbiological variables had moderate influence, with culture growth (0.075) ranked above antimicrobial resistance status (0.055). The remaining predictors contributed less: sex (0.047), referral status (0.036), number of anatomical sites with infection (0.032), presence of any comorbidity (0.028) and antibiotics prescribed on admission (0.022). Positive culture growth, antimicrobial resistance and referral from another facility generally shifted predictions towards longer stays. The effect of age did not follow a single direction: younger and older patients appeared at both ends of the SHAP distribution, and some of the oldest patients had among the shortest predicted stays. Admission ward and hospital, both categorical variables, showed wide spreads of SHAP values in both directions, indicating that predicted length of stay differed substantially between individual wards and hospitals. Sex, number of infection sites, comorbidity and antibiotics prescribed on admission had small effects with no consistent direction. Together, these findings indicate that admission ward and age were the strongest determinants of model predictions, closely followed by hospital, with culture growth and resistance status contributing additional patient-level information.

**Figure 1:**
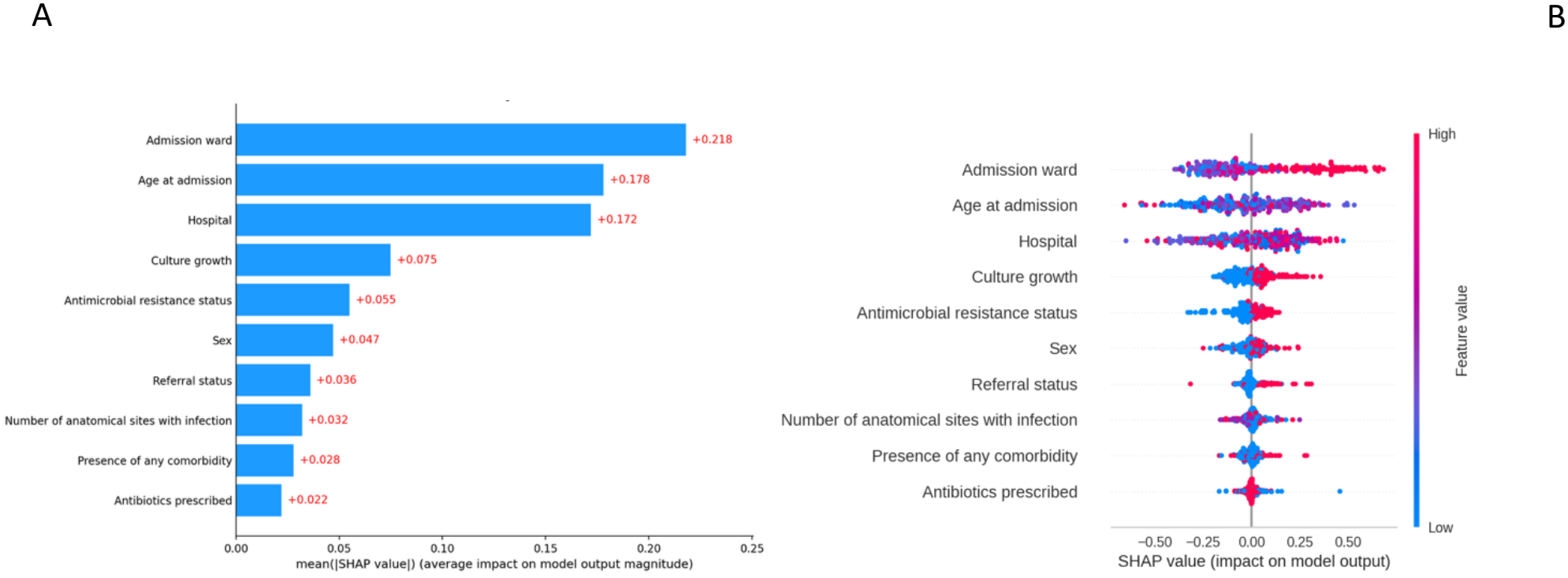
SHAP variable importance for the Random Forest model predicting hospital length of stay on the combined DARING and CAMO-Net data. (A) Mean absolute SHAP value for each predictor. (B) SHAP values for individual patients; points to the right of zero increased predicted length of stay, and color indicates the feature value (red, high; blue, low). SHAP values are on the log scale of length of stay. Antimicrobial resistance status is coded 1 = resistant, 0 = susceptible. For admission ward and hospital, colors reflect category codes and do not indicate an ordered scale.

### Inpatient mortality

When the CAMO-Net dataset was used as the test set, overall performance was modest, and no model achieved high PPV or PR-AUC, reflecting the low proportion of mortality cases (Table 4). Logistic regression showed the best discrimination, with the highest ROC-AUC (0.70) and PR-AUC (0.24), alongside a balanced accuracy of 0.62 and specificity of 0.76. However, its sensitivity was modest (0.48) and PPV remained low (0.19). Balanced Random Forest achieved the highest sensitivity (0.57), but at the expense of specificity (0.59), balanced accuracy (0.58) and overall discrimination (ROC-AUC = 0.58). SVM attained the highest specificity (0.86), but its sensitivity was low (0.34), giving a balanced accuracy of 0.60, reflecting a tendency to miss true mortality cases. Random Forest performed similarly to logistic regression on balanced accuracy (0.60) and specificity (0.77), but with lower sensitivity (0.43) and weaker discrimination (ROC-AUC = 0.60). Extra Trees offered the best balance between precision and recall, with the highest F1-score (0.29) and balanced accuracy (0.63), and a specificity of 0.81. XGBoost and Easy Ensemble were the weakest performers, both with a balanced accuracy of 0.50, no better than chance. XGBoost had low specificity (0.59), while Easy Ensemble, despite being designed for imbalanced data, had the lowest sensitivity (0.26), F1-score (0.15), ROC-AUC (0.55) and PR-AUC (0.11).

**Table 4:** Performance of machine learning models for predicting inpatient mortality on the CAMO-Net test set. Models are sorted from highest to lowest balanced accuracy; ties are ordered by higher ROC-AUC.

| **Model** | **Balanced accuracy** | **Sensitivity** | **Specificity** | **PPV** | **NPV** | **F1** | **ROC-AUC** | **PR-AUC** |
|---|---|---|---|---|---|---|---|---|
| Extra Trees | 0.63 | 0.45 | 0.81 | 0.21 | 0.93 | 0.29 | 0.65 | 0.20 |
| Logistic Regression | 0.62 | 0.48 | 0.76 | 0.19 | 0.93 | 0.27 | 0.70 | 0.24 |
| SVM | 0.60 | 0.34 | 0.86 | 0.22 | 0.92 | 0.27 | 0.64 | 0.22 |
| Random Forest | 0.60 | 0.43 | 0.77 | 0.17 | 0.92 | 0.25 | 0.60 | 0.14 |
| Balanced Random Forest | 0.58 | 0.57 | 0.59 | 0.14 | 0.92 | 0.22 | 0.58 | 0.15 |
| XGBoost | 0.50 | 0.41 | 0.59 | 0.10 | 0.90 | 0.17 | 0.56 | 0.14 |
| Easy Ensemble | 0.50 | 0.26 | 0.75 | 0.11 | 0.90 | 0.15 | 0.55 | 0.11 |

When records from both studies were combined, discrimination improved for all models, substantially for the ensemble models but only modestly for logistic regression (ROC-AUC 0.70 to 0.78, with specificity falling from 0.76 to 0.63), and the ranking of models changed markedly relative to the CAMO-Net test set results (Table 5). Balanced Random Forest, which on the CAMO-Net test set achieved the highest sensitivity (0.57) but poor discrimination (ROC-AUC = 0.58), became the best-performing model. It achieved the highest balanced accuracy (0.89), specificity (0.92), PPV (0.82), F1-score (0.84), ROC-AUC (0.96), and PR-AUC (0.89), while maintaining high sensitivity (0.86). XGBoost, among the weakest models on the CAMO-Net test set (ROC-AUC = 0.56), achieved the highest sensitivity (0.95) and NPV (0.97) in the combined data, although at the cost of lower specificity (0.66) and PPV (0.54). SVM ranked second in the combined data, with a more balanced profile. On CAMO-Net, its high specificity (0.86) came with low sensitivity (0.34), whereas in the combined data sensitivity and specificity were equal (both 0.84). Logistic regression showed the opposite pattern. It had the highest ROC-AUC (0.70) and PR-AUC (0.24) on the CAMO-Net test set but was among the weakest models in the combined data (ROC-AUC 0.78, F1-score 0.58), alongside Easy Ensemble, which performed poorly in both settings. Random Forest and Extra Trees, among the more balanced models on CAMO-Net, performed moderately in the combined data (ROC-AUC = 0.86 and 0.88, respectively). The largest differences between settings were in PPV, F1-score and PR-AUC. These were below 0.30 for all models on the CAMO-Net test set but ranged from 0.46 to 0.89 in the combined data, reflecting at least in part the higher proportion of mortality cases in the combined test set. Overall, the more flexible ensemble models benefited most from the combined data, whereas the simpler logistic regression model transferred comparatively better to unseen data.

**Table 5:** Performance of machine learning models for predicting inpatient mortality on a held-out test set from the combined DARING and CAMO-Net data. Models are sorted from highest to lowest balanced accuracy; ties are ordered by higher ROC-AUC.

| **Model** | **Balanced accuracy** | **Sensitivity** | **Specificity** | **PPV** | **NPV** | **F1** | **ROC-AUC** | **PR-AUC** |
|---|---|---|---|---|---|---|---|---|
| Balanced Random Forest | 0.89 | 0.86 | 0.92 | 0.82 | 0.94 | 0.84 | 0.96 | 0.89 |
| SVM | 0.84 | 0.84 | 0.84 | 0.69 | 0.93 | 0.76 | 0.89 | 0.68 |
| Random Forest | 0.80 | 0.82 | 0.78 | 0.62 | 0.91 | 0.71 | 0.86 | 0.70 |
| XGBoost | 0.80 | 0.95 | 0.66 | 0.54 | 0.97 | 0.69 | 0.88 | 0.72 |
| Extra Trees | 0.78 | 0.86 | 0.70 | 0.55 | 0.92 | 0.67 | 0.88 | 0.75 |
| Logistic Regression | 0.70 | 0.76 | 0.63 | 0.47 | 0.86 | 0.58 | 0.78 | 0.62 |
| Easy Ensemble | 0.70 | 0.79 | 0.61 | 0.46 | 0.87 | 0.58 | 0.76 | 0.56 |

SHAP analysis of the Balanced Random Forest, the best-performing model, showed that contextual variables contributed most to predictions of inpatient mortality (Figure 2). Hospital was the most influential predictor (mean |SHAP value| = 0.061), closely followed by ward at admission (0.059). Among patient-level variables, age at admission (0.047) and antimicrobial resistance status (0.035) had moderate influence, followed by presence of any comorbidity (0.020), while sex (0.016) and prior antibiotic use (0.004) contributed little. Older age and the presence of comorbidity generally shifted predictions towards higher mortality risk, although the effect of age was not uniform across patients. In contrast, antimicrobial resistance generally shifted predictions towards lower mortality risk, consistent with the lower proportion of patients with a resistant isolate among those who died than among survivors (36.8% vs 47.0%; Table 1). Hospital and ward, both categorical variables, showed wide spreads of SHAP values in both directions, indicating that predicted risk differed substantially between individual hospitals and wards rather than following a single trend. Sex showed no consistent direction of effect, and prior antibiotic use had a near-zero effect for almost all patients. Together, these findings indicate that where patients were treated was the strongest determinant of model predictions, with age, resistance status and comorbidity contributing additional patient-level information.

**Figure 2:**
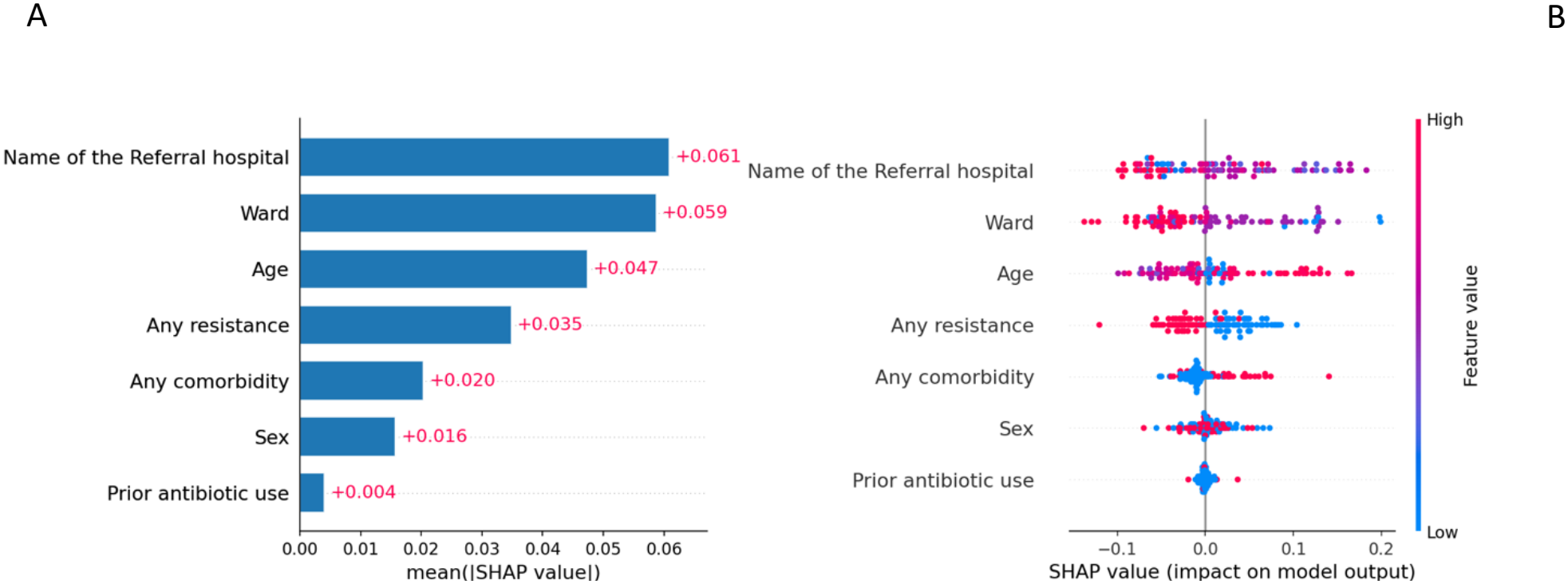
SHAP variable importance for the Balanced Random Forest model predicting inpatient mortality on the combined DARING and CAMO-Net data. (A) Mean absolute SHAP value for each predictor, showing its average contribution to predicted risk. (B) SHAP values for individual patients; points to the right of zero increased predicted mortality risk, and colour indicates the feature value (red, high; blue, low). Antimicrobial resistance status is coded 1 = resistant, 0 = susceptible. For hospital and ward, colours reflect category codes and do not indicate an ordered scale.

## Discussion

In this study, we developed and evaluated machine learning models for predicting hospital length of stay (HLOS) and inpatient mortality among patients with bacterial infectious syndromes, using routinely collected clinical and microbiological data from nine tertiary hospitals in Uganda. The two outcomes behaved differently. HLOS was predictable under both evaluation approaches. When models trained on DARING data were tested on the CAMO-Net data, the best model explained 72% of the variance in length of stay (MAE = 5.06 days), and when the datasets were combined, Random Forest explained 90% (MAE = 2.93 days). The same four models performed best in both settings. In contrast, mortality models performed strongly on the combined data (Balanced Random Forest, ROC-AUC = 0.96) but poorly when models trained on DARING data were tested on the CAMO-Net cohort. There, logistic regression achieved the best discrimination (ROC-AUC = 0.70), and no model achieved a useful PPV. For both outcomes, hospital and admission ward were among the most influential predictors. Together, these findings suggest that routinely collected data can support useful prediction of HLOS, whereas mortality prediction from the available variables remains strongly dependent on the setting in which the model was developed.

The gap between internal and cross-study performance, particularly for mortality, has several likely explanations. First, in the combined approach, records from both studies and all participating hospitals contributed to both the training and test sets, so the test set closely resembled the data the models had learned from. Validation of this kind is known to give optimistic estimates compared with validation in a separate cohort (17). Second, because hospital and ward were the strongest predictors, the models may have learned hospital- and study-specific differences in baseline mortality and HLOS. These help prediction when the test set comes from the same mix of hospitals and studies, but not when case mix or recording practices differ. Third, the proportion of deaths was higher in the combined test set than in the CAMO-Net cohort. PPV, F1-score and PR-AUC depend directly on outcome prevalence, so part of the improvement in these metrics reflects the change in prevalence rather than better discrimination. Finally, the number of deaths available for training was small relative to the flexibility of the ensemble models, which increases the risk of overfitting (18). That logistic regression transferred best to the CAMO-Net cohort is consistent with a systematic review showing that machine learning methods offer little average benefit over logistic regression for clinical prediction, particularly when sample sizes are modest and predictors are few (19). The cross-study results should be regarded as the more realistic estimate of how these models would perform in practice.

The more stable performance for HLOS likely reflects the nature of the outcome. Length of stay is a continuous outcome observed for every patient, so the models had considerably more information to learn from than for mortality, where learning depended on a relatively small number of deaths. The same tree-based ensembles (Random Forest, LightGBM, XGBoost and a stacked regressor) performed best in both settings, consistent with their ability to capture nonlinear relationships and interactions among predictors (20–23). However, RMSE was consistently larger than MAE, indicating that the models were least accurate for the minority of patients with very long stays, who are often the patients of greatest interest for bed planning.

Direct comparison with previous HLOS studies is limited because most framed the length of stay as a classification problem. In neonatal intensive care, Random Forest reached an accuracy of 0.94, improving to 0.96 with ensemble methods (24). In an emergency department setting, gradient boosting predicted prolonged stay with an accuracy of 75% and an AUC of 75.4% (25). In a large study based on electronic health records, XGBoost achieved an AUROC of 0.891 for predicting stays of seven days or more, and Random Forest retained good performance on external validation (AUROC 0.804) (26). Other studies have similarly reported strong discrimination for boosted tree models (27). By modelling HLOS as a continuous outcome, our approach estimates expected days in hospital rather than the probability of exceeding a threshold, which may be more directly useful for bed and staffing planning (28), although it prevents direct comparison of performance metrics.

Positive culture growth, antimicrobial resistance and referral from another facility were associated with longer predicted stays. This is consistent with previous work from Uganda, in which patients with resistant infections stayed, on average, 1.2 days longer than those with susceptible infections (29), and with studies from other settings that link resistance to prolonged admission (5–8). Referred patients may present later in their illness or with more complex disease, and positive culture growth may identify patients with confirmed, more severe infection. However, referral status was not associated with length of stay in unadjusted analyses, and its contribution to the model was small, so this finding should be interpreted with caution. In contrast, the effect of age did not follow a single direction, and some of the oldest patients had among the shortest predicted stays. A likely explanation is that patients who died during hospital stay were retained in the HLOS analysis. Because inpatient death ends the hospital stay, older and more severely ill patients who die shortly after admission may contribute short HLOS. Therefore, the model may not fully distinguish between short stays resulting from rapid recovery or those resulting from early in-hospital moratlity. Previous studies of AMR and length of stay have addressed this by treating death and discharge as competing events (8). However, it is also possible that age was not a strong independent predictor of HLOS, as previous studies have reported that age alone may contribute limited predictive value for length-of-stay outcomes once other indicators of patient condition are considered (30).

Older age and the presence of comorbidity increased predicted mortality risk. In contrast, antimicrobial resistance was associated with lower predicted mortality risk, and resistant isolates were less common among patients who died than among survivors. This contradicts cohort studies linking resistant infections to higher mortality (6,7) and machine learning studies of resistant bloodstream infections (31), and is unlikely to reflect a protective effect of resistance. However, this may reflect a difference in healthcare access, timing of presentation, microbiology testing. Similar challenges were highlighted by Aiken et al. (2025). The investigators found no statistically significant difference in mortality between patients with third-generation cephalosporin-resistant and susceptible. They also suggested that late presentation to healthcare facilities and limited access to critical care could obscure the contribution of resistance to bloodstream infection-associated mortality (31). Furthermore, microbiological testing may be selective, with patients more likely to be cultured following treatment failure or prior antibiotic exposure. Patients who died early in their admission may also have had less opportunity for samples to be collected and processed, and microbiological testing practices may have differed between hospitals and wards. Resistance status may therefore partly identify patients who survived long enough to be investigated, rather than capturing the effect of resistance itself. The same mechanism may have contributed to the association between resistance and longer stays. The contribution of antimicrobial resistance to our model predictions should therefore be interpreted cautiously and not as evidence of a causal or protective effect. However, these patient-level variables were outranked by hospital and admission ward. The admission ward is likely to act partly as a marker of illness severity and care pathway, for example, distinguishing patients admitted to intensive care or medical wards from those admitted to surgical or maternity wards. The hospital may capture differences between facilities in case mix, staffing, diagnostic capacity, and record-keeping. Sex and prior antibiotic use contributed little. SHAP values describe how a model uses each predictor rather than causal effects, so these associations should not be interpreted as the effect of changing any individual predictor (32).

The dominance of hospital and ward in both models has important implications. A model that relies heavily on hospital identity cannot be applied directly to hospitals not represented in its training data, and its predictions may become outdated if staffing, services or patient flows change at participating hospitals. At the same time, the strong hospital effect suggests that outcomes for comparable patients differ across facilities, which may merit investigation.

Future work should assess performance using leave-one-hospital-out validation (17). It should also examine whether replacing hospital identity with measurable facility characteristics, such as bed capacity, availability of intensive care or laboratory capacity, preserves predictive performance while making models more transferable.

Of the two models, the HLOS model is closer to practical use. Across studies, its performance suggests that the expected length of stay could be estimated at admission to support bed management, staffing and discharge planning. Patients with resistant or culture-positive infections, who are predicted to stay longer, could also be prioritised for antimicrobial stewardship review. The mortality model, in its current form, is not ready for clinical use. On the CAMO-Net test set, its PPV was low, so most patients flagged as high risk would survive. Mortality prediction in these settings is likely to require additional predictors measured at admission, such as vital signs, laboratory results or validated severity scores (33), before it can reliably support triage or escalation decisions. As electronic medical records and laboratory information systems expand across Uganda, such data may become routinely available, making it feasible to develop and update models of this kind within routine care.

A strength of this study is that models were evaluated both internally and across two separate studies, revealing differences in transferability that internal validation alone would have missed. This study also has several limitations. First, data were collected retrospectively from nine tertiary hospitals, and findings may not generalise to lower-level or private facilities. Because the CAMO-Net and DARING studies were conducted at the same hospitals, our cross-study validation assessed transfer between studies and time periods rather than to new hospitals. Second, the number of deaths was modest, limiting the complexity of mortality models that could be reliably fitted (17). Third, although predicted probabilities were calibrated during model development, calibration was not assessed on the test sets, and good calibration is essential before risk estimates can guide clinical decisions (34). Fourth, patients who died were included in the HLOS analysis, so the predicted length of stay combines time to recovery and time to death. Fifth, variables with more than 50% missing data were excluded, and microbiology results were not available for all patients. This may have excluded informative predictors and introduced bias if testing practices differed between patients or hospitals. Finally, important predictors such as illness severity scores, vital signs, and nutritional status were unavailable (33,35).

Future work should validate these models prospectively at hospitals not included in model development, report calibration alongside discrimination, and model length of stay using methods that account for in-hospital inpatient death. It should also incorporate additional admission data, such as vital signs and laboratory results. Models will need periodic updating as resistance patterns, treatment practices and hospital services change.

Machine learning models using routinely collected clinical and microbiological data showed promising performance in predicting HLOS among patients with bacterial infectious syndromes in nine tertiary hospitals. HLOS prediction remained strong across the DARING and CAMO-Net data resources, suggesting potential to support bed-capacity planning, discharge planning and resource allocation in LMICs. However, mortality prediction was less transferable across the two data resources than in the combined dataset. Further work should prioritize variables available at the point of admission to enable earlier risk prediction and clinical application. Prospective validation, assessment of the model calibration and evaluation in new hospitals are also required before clinical implementation in new hospitals.

## Materials and methods

### Study data, sources and variables

The study utilised data collected between April 2020 and November 2025, at nine tertiary hospitals in Uganda: Masaka, Mbarara, Mbale, Kabale, Gulu, Lira, Jinja, Arua and Soroti. The dataset comprised 2,511 patient records from two studies: 598 from the Centres for Antimicrobial Optimisation Network (CAMO-Net) study (36) and 1,913 from the Data-Driven Infrastructure for Combating Antimicrobial Resistance in Uganda (DARING) study. The DARING study expanded a data resource established through CAMO-Net to support the development of more robust machine learning models for predicting patient outcomes. Data was retrospectively extracted from patient files and the hospital records for patients who had been admitted for at least 48 hours and had undergone microbiological testing as part of routine care. The extracted variables included patient demographics, antibiotic exposure before and during admission, culture and antimicrobial susceptibility test results, clinical parameters like comorbidities, and treatment outcomes like death. HLOS was defined as the number of days between hospital admission date and date of discharge or death for each hospitalization episode. Patients who died during admission were retained in the HLOS model analysis, their length of stay was calculated up to the date of death. Inpatient mortality was determined from patient records; patients documented as having died during the admission were classified as having experienced the outcome.

### Data preparation and variable selection

Data were prepared separately for each outcome. All 2,511 records (1,913 from DARING and 598 from CAMO-Net) were included in the inpatient mortality analysis, and patients not documented as having died during the admission were classified as survivors. For the HLOS analysis, records were included only if length of stay could be calculated in days from a recorded admission date and discharge date or date of death. Of the 2,511 records, 153 (149 from DARING and 4 from CAMO-Net) were excluded: 104 patients who self-discharged or were lost to follow-up (103 DARING, 1 CAMO-Net), 47 patients referred to the national referral hospital, whose total length of stay was therefore not observed (45 DARING, 2 CAMO-Net), and 2 records with a missing discharge date (1 from each study). The HLOS analysis therefore included 2,358 records (1,764 from DARING and 594 from CAMO-Net).

Predictor variables with more than 50% missing observations were excluded. For the HLOS analysis, variables with lower levels of missingness were imputed using Multivariate Imputation by Chained Equations (MICE) (37). No imputation was performed for the inpatient mortality analysis. Categorical predictors were one-hot encoded, and continuous variables were transformed as appropriate. Because HLOS was right-skewed, it was log-transformed before model training. Predictions were back-transformed to days before RMSE and MAE were calculated. Candidate predictors for each outcome were identified with input from clinicians and guidance from the literature, considering clinical relevance and interpretability. The candidate variables were then evaluated through an iterative feature selection process. Predictors were retained when they improved model performance while maintaining model stability and clinical relevance.

The final HLOS model included hospital, age at admission, biological sex, admission ward, presence of any recorded comorbidity (yes/no), antimicrobial resistance status, number of anatomical sites with infection, antibiotics prescribed on admission (yes/no), culture growth, and referral status (whether patient was referred from another healthcare facility). The final mortality model included hospital, age at admission, biological sex, admission ward, presence of any comorbidity, antimicrobial resistance status, and prior antibiotic use.

### Model development

Models were evaluated under two data-splitting strategies: cross-study validation and internal validation. For the first evaluation approach, the DARING dataset was randomly divided into training (70%), validation (30%), and test (30%) sets, and CAMO-Net was used as the test set. The training set was used to fit the model’s parameters. Hyperparameters were tuned using five-fold cross-validation within the training set, and the validation set was used for model selection and, for mortality, probability calibration and threshold selection. The held-out test set was used only after those decisions were complete to estimate performance on unseen data. For the second approach, records from both studies were combined and randomly partitioned into training (70%), validation (15%), and test (15%) sets. The datasets contributed complementary patient-level clinical and microbiological information collected at participating hospitals. However, in both approaches for the inpatient mortality model, the datasets were randomly split into 70:30 training-testing split. This was used because of the modest number of inpatient deaths. A separate validation set was not created to avoid further reduction of the number of death events available for model development and evaluation.

For **HLOS,** several machine learning regression algorithms were implemented to capture complex interactions among clinical and demographic variables. These included Random Forest Regressor (38), Extreme Gradient Boosting (XGBoost) Regressor (21), Gradient Boosting (GBoost) Regressor (22), Light Gradient Boosting Machine (LightGBM) Regressor (23), Elastic Net (39), Support Vector Regressor (SVR) (40), CatBoost (41) and a Stacked Regressor. The Stacked Regressor combined the three best-performing of the individual models. Hyperparameters were optimised on the training set via a grid search with five-fold cross-validation, focusing on the learning rate, maximum tree depth, number of estimators, and regularisation strength. This approach minimised bias and variance generalisation performance. Model performance was assessed using standard regression metrics including Mean Absolute Error (MAE), Root Mean Square Error (RMSE) and coefficient of determination (R²) (42,43).

For **inpatient mortality**, several machine learning classifiers were applied, including Logistic Regression, Support Vector Machines (SVM), Random Forest, Extra Trees (44), Balanced Random Forest (45), Easy Ensemble (46), and Extreme Gradient Boosting (XGBoost). Because mortality events were substantially less frequent than survival outcomes, the minority mortality class (“died”) was upsampled in the training data via random resampling with replacement until class parity with the majority class (“did not die”) was achieved. To further improve model performance, class weighting was learning and better learn from the minority mortality class. In contrast, Balanced Random Forest and Easy Ensemble addressed class imbalance internally through ensemble-based balanced sampling strategies. Model hyperparameters were optimised within the training set using randomised search with stratified five-fold cross-validation, using the area under the precision (PPV)–recall curve (PR-AUC) as the optimisation objective. Following model fitting, probability estimates were calibrated on the validation set using Platt scaling (sigmoid calibration) (47). Classification thresholds were then selected on the validation set to maximise balanced accuracy. Final model performance on the test data was evaluated using discrimination metrics, including the area under the receiver operating characteristic curve (ROC-AUC) and PR-AUC, together with sensitivity, specificity, precision (PPV), negative predictive value (NPV), F1-score, and balanced accuracy (48).

### Variable importance

Variable importance analysis was done using SHapley Additive exPlanations (SHAP) (32), focusing on the best model to get more insights into how the features were affecting the model’s predictive ability, subsequently supporting interpretability and clinical relevance of the model outputs. All data preprocessing and analysis was done in Python v3.11. This research was conducted using computational facilities at the African Centre of Excellence in Bioinformatics and Data-Intensive Sciences, based at the Infectious Diseases Institute, Makerere University, Kampala, Uganda (49,50).

## Data Availability

The data underlying the findings of this study are available through the Antimicrobial Resistance Database (AMRDB) hosted by the Infectious Diseases Institute and can be accessed upon reasonable request via https://amrdb.idi.co.ug/. Access to the data is subject to applicable ethical and institutional requirements to protect patient confidentiality

## Acknowledgements

The High-Performance Computing for HIV Research Excellence (HPC4HIV) grant funded by the US National Institutes of Health (Award Number 1G11TW013072-01), and the Data Science for Health Discovery and Innovation in Africa (DS-I Africa) – eLwazi Open Data Science Platform (Award Number 1U2CEB032224-01) provided support for computational infrastructure.

## Declarations

### Ethics approval and consent to participate

This study was approved by the Infectious Diseases Institute, Makerere University Ethics Committee (IDI-REC-2023-67) which also granted a waiver of consent. The study was also approved by the Uganda National Council for Science and Technology (UNCST - HS3690ES). No participants’ identification information will be used in the dissemination or publication of the study results.

### Consent for publication

Not applicable.

### Availability of data and materials

The datasets analysed in this study were obtained from the DARING study (n = 1,913) and the CAMO-Net study (n = 598), conducted across nine tertairy hospitals in Uganda between April 2020 and November 2025. However, due to patient confidentiality and institutional data-sharing agreements, the raw patientlevel datasets are not publicly available. Anonymised and aggregated data supporting the findings of this study, together with the full machine learning codebase, are openly accessible in the PatientOutcomes GitHub repository: https://github.com/RachealClaire/Patient-Outcomes and archived with a DOI via ZENODO (DOI: https://doi.org/10.5281/zenodo.20854094). Requests for access to the underlying patient-level data can be submitted through the AMR Data Repository (AMRDB) at https://amrdb.idi.co.ug/. Access will be granted on a case-by-case basis, subject to ethical approval and institutional guidelines.

### Authors’ contributions

RCK, Henry Mutegeki, CT, FD, RG, and DMB data curation. RCK, PN, KM, LM, AW, and RG writing and original draft preparation. RCK, Henry Mutegeki, and AW performed formal analysis. RG, DJ, AHH, Hope Mackline, AK, FK, JM, and TMR conceptualization. RKC, CT, FD, HN, VT, EN, SN and ET participated in investigation in particular investigation. RCK, FD, <u>Henry</u> <u>M</u>utegeki, and AW created the data visualizations. RG performed supervision. AK, AHH and RG acquired funding. All authors performed writing, reviewing and editing of the manuscript. All authors read and approved the final manuscript.

